# Feasibility of the ‘See, Listen, Act’ intervention to address older adults’ perspectives on quality of rehabilitation

**DOI:** 10.64898/2026.12.03.26369120

**Authors:** Anne L. Lubbe, Marjon van Rijn, Wim G. Groen, Cees M.P.M. Hertogh, Margriet C. Pol, Bianca M. Buurman

## Abstract

**Background:** Evidence increasingly describes what older adults consider important for the quality of geriatric rehabilitation (GR), but incorporating their perspectives into everyday practice remains challenging.

**Objective:** To explore the feasibility of the ‘See, Listen, Act’ intervention, which aims to support healthcare professionals (HCPs) in recognising and incorporating older adults’ perspectives on the quality of GR in everyday practice.

**Methods:** This feasibility study was conducted in a GR setting in the Netherlands. The intervention comprised an educational programme incorporating virtual reality, a visual communication tool, and a structured discharge conversation. Feasibility was explored through interviews with older adults, observations, field notes, and feedback from HCPs across six Bowen’s feasibility framework areas: acceptability, implementation, practicality, adaptation, integration, and limited efficacy testing. Limited efficacy testing was done by comparing Generic Compass data on perceived quality of GR descriptively between independent groups of older adults assessed before and after intervention introduction.

**Results:** The educational programme was generally well accepted and stimulated reflection on the older adult’s perspective. Use of the visual communication tool and structured discharge conversation remained limited. Barriers to using these components included time constraints, cognitive impairments, overlap with existing routines, limited ownership, high workload, and staff turnover. Older adults who used the visual communication tool generally valued discussing issues meaningful to them, although not all wanted additional structured conversations. Generic Compass scores were descriptively higher after intervention introduction. However, different groups of older adults were assessed.

**Conclusions:** Feasibility differed across intervention components. The educational programme was well accepted and encouraged HCPs to reflect on older adults’ perspectives on the quality of GR, whereas integration of the other components into routine practice remained challenging. Although perceived quality of GR was higher after intervention introduction, effectiveness remains uncertain. Further refinement should focus on flexible use of intervention components, alignment with existing workflows, multidisciplinary ownership, and organisational support.

**Key points:**

- The See, Listen, Act intervention was developed to support healthcare professionals in recognising and incorporating older adults’ perspectives on the quality of geriatric rehabilitation.
- Feasibility differed across intervention components: the educational programme was well accepted and stimulated reflection, whereas use of the communication tool and structured discharge conversation remained limited.
- Integrating person-centred practices into routine rehabilitation requires more than raising awareness; fit with existing workflows, multidisciplinary ownership, and organisational support are also important.
- Future development should focus on flexible use and further refinement of intervention components alongside explicit implementation planning.

## Introduction

The quality of geriatric rehabilitation (GR) can be observed from multiple perspectives, including those of managers, healthcare professionals (HCPs) and older adults and their relatives. Although quality improvement has traditionally been strongly informed by professional and organisational perspectives, increasing attention is being paid to older adults’ individual needs, preferences, and experiences of rehabilitation and to what they consider important for high-quality GR care.

In our recent studies, we have provided insight into what older adults consider important for quality of GR (1–3). Together, these studies highlight the importance of person-centred relationships and communication, involvement in the rehabilitation process, and care that is responsive to individual and changing needs. A Virtual Reality (VR) movie was subsequently developed to translate these insights into an experiential learning approach for HCPs, allowing them to experience rehabilitation from the perspective of an older adult (4).

However, increasing HCPs’ awareness of what older adults consider important for quality of GR does not necessarily result in these perspectives being incorporated into everyday practice. Education alone is often insufficient to change established routines. Practical tools that facilitate conversations between HCPs and older adults may help translate increased awareness into everyday practice by supporting discussion of older adults’ individual needs and preferences.

To support the translation of evidence into practice, a multicomponent intervention, called ‘The See, Listen, Act intervention’ was co-created with older adults and HCPs. The See, Listen, Act intervention consisted of an educational programme, including the VR movie described above, to increase HCPs’ awareness of older adults’ perspectives on the quality of GR; a visual communication tool to support conversations about the perspectives of older adults on the quality of GR throughout rehabilitation; and a structured discharge conversation to reflect on the older adult’s experiences of the quality of GR.

The development and feasibility assessment of the See, Listen, Act intervention were guided by the Medical Research Council (MRC) framework for developing and evaluating complex interventions (5, 6). Within this framework, the present study comprised two consecutive phases: (1) development of the intervention and (2) assessment of its feasibility in GR practice. The intervention was developed through a co-creation process structured using a Design Thinking approach (7), involving HCPs and an older adult receiving GR and informed by findings from our previous studies on older adults’ perspectives on the quality of GR (1–4). A detailed description of the development process is provided in Appendix 1.

The aim of this study was to explore the feasibility of the See, Listen, Act intervention from the perspectives of older adults and HCPs. Guided by the Bowen feasibility framework, feasibility was explored in terms of acceptability, implementation, practicality, adaptation, integration, and limited efficacy testing (8). We explored limited efficacy by examining perceived quality of GR using the Generic Compass Questionnaire (9) in separate groups of older adults assessed before and after the intervention’s introduction.

## Methods

### Study design and setting

This single-centre feasibility study using qualitative and quantitative methods was guided by the Medical Research Council (MRC) framework for developing and evaluating complex interventions (5, 6). The MRC framework provided the overarching structure for the iterative development and feasibility assessment of the See, Listen, Act intervention. Within this broader process, the Bowen feasibility framework was used to operationalise the assessment of feasibility in everyday practice (8). Six of the eight domains described by Bowen et al. (8) were assessed: acceptability, implementation, practicality, adaptation, integration, and limited efficacy testing. These domains were selected based on their relevance to understanding whether and how the intervention could be implemented and integrated into routine GR practice. The remaining domains, demand and expansion, were beyond the scope of this study. The intervention development process is summarised in Appendix 1.

The study was conducted between the second of February 2025 and 19 June 2026 on a GR department in the Netherlands, comprising 45 beds and approximately 50 HCPs. The department serves a heterogeneous population of older adults with diverse diagnoses and functional needs. Feasibility testing took place over a three-month period, following a one-month preparatory period during which HCPs received training in the use of the intervention.

#### Intervention; See, Listen, Act

The multicomponent intervention aimed to support HCPs in recognising and incorporating older adults’ perspectives on the quality of GR into everyday practice (Figure 1). It consisted of three components. Perspective-taking was a central element of the educational programme, in which HCPs were encouraged to step into the perspective of an older adult undergoing rehabilitation and reflect on how rehabilitation may be experienced from this perspective.

##### (1) Educational programme for HCPs

The educational programme for HCPs included a 15-minute virtual reality (VR) movie, practical exercises, and guided reflection. The VR movie follows an older adult throughout the rehabilitation journey through her eyes, from hospitalisation and admission to a geriatric rehabilitation centre to returning home. Guided by the principles of experiential learning, the research team designed the VR movie to translate research findings into an accessible, practice-oriented learning experience (10), further details on the development, script, and scenes of the VR movie have been reported previously (4).

The practical exercises consisted of three simulated situations performed in pairs, with one participant taking the role of an HCP and the other that of an older adult undergoing rehabilitation. The situations involved the use of a patient lift, assistance with eating, and being transported in a wheelchair. For each situation, participants received role-specific instructions intended to facilitate perspective-taking and allow them to experience the interaction from the position of either the HCP or the older adult. Following the exercises, participants were invited to reflect on their experiences and discuss them with one another in a researcher-facilitated group discussion.

##### (2) Visual communication tool

The visual communication tool (appendix 2) was designed to facilitate conversations about aspects of GR that may be important to individual older adults. It addresses expectations of rehabilitation, involvement in decision-making, understanding of information, support from family and friends, rehabilitation activities and what works for me, preferred approaches to communication, and activities the older adult would like to be able to resume at home. The tool also provides space to explore who the older adult is as a person during rehabilitation. During the educational programme, participants completed the tool while imagining themselves as an older adult undergoing rehabilitation. This exercise encouraged them to reflect on what would matter to them during rehabilitation and how they would want HCPs to communicate and interact with them, while also familiarising them with the tool before its use in practice.

##### (3) Structured discharge conversation

The structured discharge conversation was designed to facilitate reflection on the older adult’s experiences of rehabilitation at discharge. During the educational programme, participants received instructions on the purpose and use of the discharge conversation and were introduced to pocket cards containing the guiding questions, for example experiences of rehabilitation, topics addressed in the visual communication tool, and recommendations for HCPs. The intended procedure for incorporating the conversation into multidisciplinary practice was also explained. During multidisciplinary team meetings, responsibility for conducting the discharge conversation was assigned to a rotating member of the multidisciplinary team. The HCP conducting the conversation was subsequently asked to provide feedback to the researcher on its use in practice.

…

**Figure 1.**
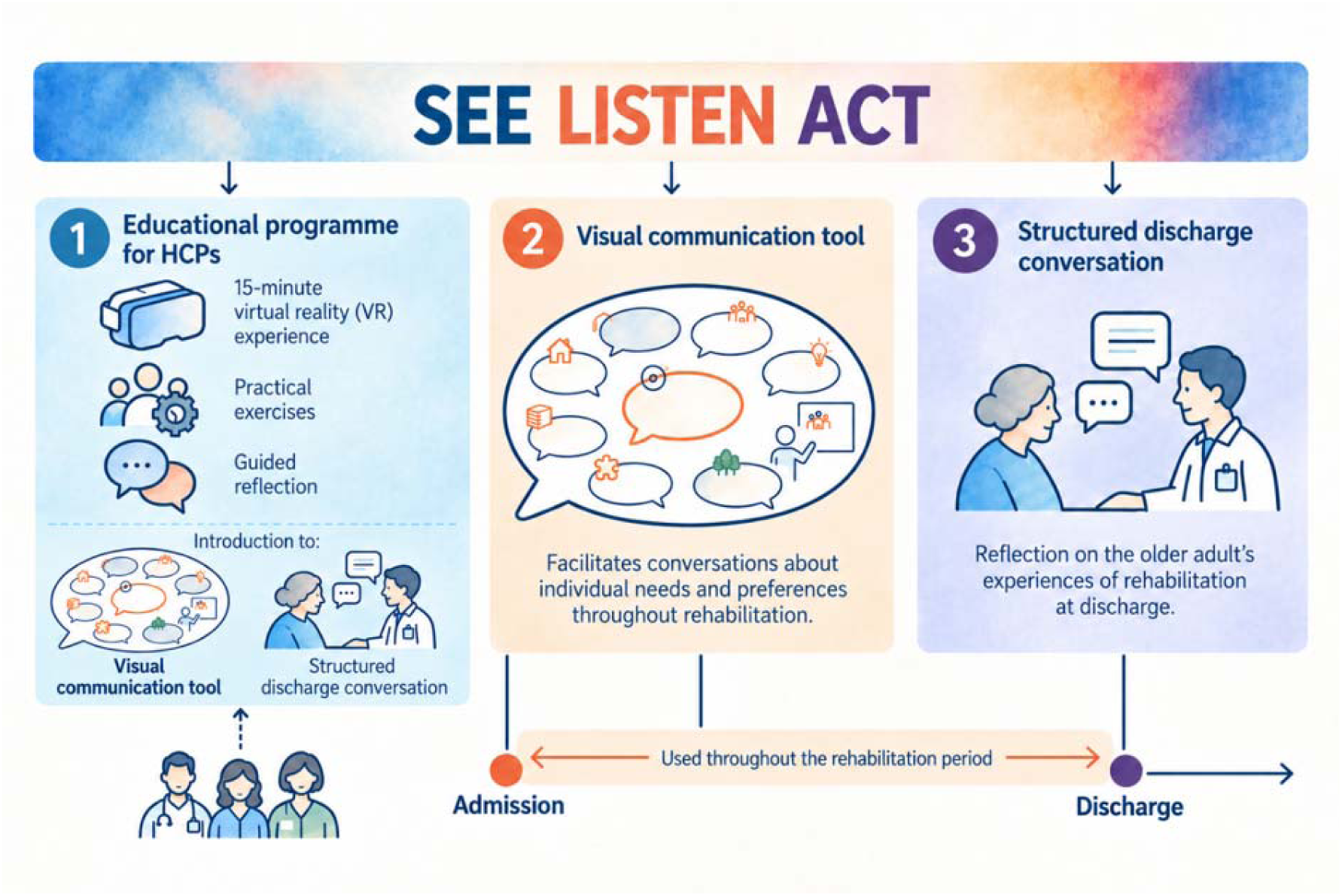
The See, Listen, Act intervention. The content and structure of the figure were developed by the authors. Generative AI (OpenAI ChatGPT6.1 Sol) was used to support the visual design and layout.

### Participants

Two stakeholder groups were involved in the study: older adults receiving GR and HCPs.

All HCPs working at the participating GR department were invited to participate in the educational program. During the feasibility testing period, all HCPs and facility staff were involved in implementing the intervention in everyday practice. All consecutively admitted older adults were eligible to receive the intervention as part of their rehabilitation, regardless of whether they participated in the study. Older adults who did not participate in the research continued to receive usual care.

Older adults were invited to participate in the interviews by physicians specialised in the care of older adults and therapists employed at the participating GR department. These HCPs informed potential participants about the study and its aims. If an older adult expressed interest in participating, the researcher (AL) provided further information, answered questions, and obtained written informed consent before the interview.

### Data collection

Data collection was guided by six feasibility domains described by Bowen et al. (8): acceptability, implementation, practicality, adaptation, integration and limited efficacy. Data were collected over the three-month feasibility testing period using qualitative and quantitative methods.

#### Qualitative Data Collection

Qualitative data were collected through semi-structured interviews with older adults, observations and field notes, and informal conversations and discussions with HCPs. These data sources were used to explore the feasibility of implementing the intervention across the six selected Bowen domains. These domains informed the analysis of the qualitative data but were not used as predefined categories for presenting the findings.

Semi-structured interviews with older adults explored their expectations and experiences of rehabilitation, involvement in the rehabilitation process, person-centred care, experiences with specific intervention components, and perceptions of quality of care. Interviews were conducted by [AL], using a topic guide (Appendix 3), audio-recorded and transcribed verbatim.

During the feasibility period, researcher AL was present in the rehabilitation centre approximately one day every two weeks for a structured field log and maintain familiarity with the rehabilitation context. A structured field log was maintained to document implementation processes, including HCP responses to the intervention, barriers and facilitators to its use, implementation activities, team dynamics, and adaptations made during implementation.

Informal conversations and discussion with HCP perspectives were noted in the same field log. Two focus groups with HCPs were planned at the end of the feasibility period.

#### Quantitative Data Collection: Perceived Quality Of GR

Perceived quality of GR was assessed using the Generic Compass questionnaire (Appendix 4) (9) as part of the limited efficacy testing. Questionnaire data were collected from independent groups of older adults before and after the introduction of the intervention to descriptively explore perceived quality of GR during these two periods. Older adults admitted during the respective data collection periods were invited to participate in the questionnaire study. They received information about the study and provided written informed consent prior to data collection. Physicians distributed the questionnaires to eligible older adults, who were encouraged to complete and return them independently.

### Data analysis

#### Qualitative Analysis

Qualitative data were analysed using a hybrid deductive–inductive approach, informed by Bingham et al. (11). Interviews with older adults were audio-recorded, transcribed verbatim, and analysed using MAXQDA 24. The six feasibility areas derived from Bowen et al. (8) acceptability, implementation, practicality, adaptation, integration and limited efficacy formed the overarching deductive analytical framework. Within these predefined areas, interview data were analysed inductively to identify patterns and findings relevant to the feasibility of the intervention. Coding and analysis were conducted by the primary researcher (AL), with interpretations discussed with the research team throughout the analytical process.

Field notes recorded by the primary researcher (AL) throughout the feasibility phase constituted a second qualitative data source. These included observations on the rehabilitation centre and notes from informal conversations with HCPs, older adults, and team managers, particularly regarding experiences with and implementation of the intervention. Interview data and field notes were initially examined as separate data sources and subsequently brought together within the six feasibility areas. Both sources were given equal consideration in the overall interpretation.

Convergent and divergent findings across data sources were retained and considered in interpreting the feasibility of the intervention.

#### Quantitative Analysis

Quantitative questionnaire data were analysed using IBM SPSS Statistics version 28. Frequencies and percentages were calculated for each Generic Compass item separately for the groups assessed before and after the introduction of the intervention. These item-level distributions were compared descriptively.

### Ethics

This study was approved by the Medical Ethics Review Committee (METC) of Amsterdam UMC (2025.0408). Detailed information about the study was provided to participants through an information sheet outlining the purpose of the study and procedures. The study included only participants who voluntarily agreed to participate and signed the informed consent form.

## Results

### Participants and exposure to the intervention

#### Healthcare Professionals

A total of 39 HCPs participated, representing a range of professional disciplines (Table 1). Eight invited HCPs did not attend the educational programme, because of illness and other education.

**Table 1.** Participants education sessions.

| Discipline | N= |
|---|---|
| Elderly care physician | 3 |
| Physiotherapist | 6 |
| Occupational therapist | 2 |
| Nurse | 11 |
| Certified nursing assistant | 7 |
| Facility staff member | 4 |
| Other (e.g. social worker, dietitian, administrative staff member) | 6 |

#### Older Adults

During the feasibility phase, 106 older adults with a formal indication for GR were admitted to the rehabilitation centre and received care from HCPs who had participated in the educational programme. The extent to which individual older adults were exposed to specific intervention components varied.

Nineteen older adults completed the Generic Compass questionnaire (9), of whom ten also participated in a semi-structured interview. Participant characteristics of the interviewed older adults are presented in Table 2.

**Table 2.** Participants older adult interviews.

| **Older adult** | **Sex** | **Age (years)** | **Duration (days)** | **Diagnose** | **Barthel start** | **Barthel end** |
|---|---|---|---|---|---|---|
| 1 | F | 70-75 | 11 | Orthopedic surgery | 10 | 18 |
| 2 | M | 76-80 | 19 | Other | 12 | 18 |
| 3 | F | 76-80 | 9 | Trauma | 13 | 18 |
| 4 | M | 60-65 | 48 | Stroke | 9 | 16 |
| 5 | M | 70-75 | 62 | Stroke | 6 | 16 |
| 6 | F | 81-85 | 14 | Orthopedic surgery | 11 | 18 |
| 7 | F | 76-80 | 16 | Orthopedic surgery | 10 | 18 |
| 8 | F | 70-75 | 11 | Orthopedic surgery | 10 | 18 |
| 9 | M | 70-75 | 12 | Stroke | 10 | 16 |
| 10 | F | 81-85 | 40 | General medical conditions | 17 | 20 |

### Experiences with the intervention components

The findings are presented according to six feasibility areas of the Bowen framework (8): acceptability, implementation, practicality, adaptation, integration, and limited efficacy testing. As the first five areas were closely interrelated in the findings, they are presented thematically across the intervention components rather than as separate domains. Limited efficacy testing is reported separately using descriptive Generic Compass questionnaire data (9).

#### Educational Programme

Logbook observations suggested that the educational sessions were generally well accepted by HCPs and increased their awareness of the perspective of older adults. HCPs perceived the sessions as informative and valuable for everyday practice. Although engagement varied, participants became increasingly involved during the sessions, and the experiential exercises stimulated reflection on their own professional behaviour. Discussions during the educational sessions also highlighted interpersonal challenges, particularly regarding how to address colleagues’ communication or behaviour towards older adults and provide constructive feedback to peers.

HCPs also recommended incorporating the educational programme into the onboarding programme for new staff.

> “Oh, this is actually quite intense.”
>
> *“It* feels *very familiar.”*
>
> *“And* then *you realise: oh yes, I sometimes do that too.”*

(Nurses)

#### Visual Communication Tool

Regarding acceptability, experiences with the visual communication tool varied. Older adults who engaged with the tool generally valued the opportunity to discuss topics that were meaningful to them. Some described experiencing interest from HCPs, feeling acknowledged, and developing a stronger therapeutic relationship through these conversations. However, not all older adults considered additional structured conversations necessary. Some HCPs also expressed reservations about the tool, as explicitly discussing what matters to an older adult could raise expectations or generate requests that could not always be accommodated within GR.

> *“The conversation about the dots, someone is genuinely interested for a moment in who you are and what they should take into account.”* (Older adult 2)
>
> *“Sometimes, when you discuss these things explicitly, people start asking for things that we cannot always provide. That can be difficult, because you do not want to create expectations that we cannot meet.”* (Nurse)

Implementation of the visual communication tool in routine everyday practice remained limited. HCPs indicated that relationship building and conversations about individual needs often occurred informally throughout routine care rather than during a scheduled conversation using the tool. Regarding practicality, several factors affected the use of the tool in routine care. HCPs indicated that its current format was less suitable for some older adults with cognitive impairments. Introducing the tool also required time to explain its purpose and provide an opportunity for conversation.

Older adults emphasised the importance of HCPs actively listening and asking how they preferred to be approached. Several valued having dedicated time for conversations that focused on them as individuals rather than solely on the rehabilitation process. At the same time, they recognised that workload could limit opportunities for such conversations.

> *“The performance demands and workload make seeing the person behind the patient disappear beyond the horizon. That’s unfortunate for the people as well—they say so themselves—but behind the scenes there is too little direction to do things differently.”* (Older adult 5)

Regarding practicality, continuity of care appeared relevant to how the visual communication tool could be used in practice. Older adults considered continuity important for building relationships and indicated that seeing the same HCPs reduced the need to repeatedly introduce themselves. When such continuity was lacking, the visual communication tool was perceived as potentially helpful in supporting conversations.

> *“ Yes, I started using the visual communication tool with an intern. That was nice, but we didn’t finish it. I did think it included useful topics to talk about.”* (Older adult 2)
>
> *“Every person is different. If you see the person you are working with, they recover faster.”* (Older adult 8)

Several suggestions for adaptation of the tool emerged from the interviews. Older adults suggested expanding the tool to include emotions and feelings, which could facilitate conversations and potentially improve its accessibility for older adults with cognitive impairments. Both older adults and HCPs emphasised the importance of greater clarity regarding mutual expectations between HCPs and older adults and of providing feedback on how information shared during conversations was subsequently used.

> *“The emotional side should receive attention in the visual communication tool. Are you afraid, happy, angry, or sad? That can help start a conversation or help understand a thought or reaction.”* (Older adult 5)

### Structured discharge conversation

Implementation of the structured discharge conversation remained limited. Written feedback was received from four HCPs who had conducted the conversation, while experiences with its use were also discussed during informal conversations with HCPs. Regarding integration, some HCPs perceived overlap with existing medical discharge consultations, which were described as focusing primarily on practical and medical topics. The distinct role of the structured discharge conversation alongside existing discharge procedures was therefore not always evident. This indicated a need for further adaptation to clarify how the conversation could complement existing discharge procedures while creating space to address aspects of the quality of GR that are important from the perspective of older adults.

### Implementation and integration into routine practice

Integration of the intervention into routine practice remained limited. The feasibility study took place during a period of considerable organisational instability. Over the six-month study period (including the intervention development), three different managers were responsible for the rehabilitation centre, and substantial turnover also occurred among HCPs. By the end of the study, two members (out of nine) of the original development team remained. Observations and informal conversations during the feasibility phase also indicated high workload, staff absence, and competing demands from other ongoing projects.

These circumstances also affected the planned qualitative data collection. Two focus groups with HCPs were scheduled at the end of the feasibility phase. However, despite repeated attempts to recruit participants and arrange a suitable time, insufficient HCPs were available to conduct them. The focus groups were therefore cancelled to avoid placing additional burden on staff.

Implementation of the intervention into routine practice remained limited. HCPs showed limited ownership of the intervention within the multidisciplinary team, and responsibility for continued use of the intervention was not consistently embedded across professional disciplines. Conversations about older adults’ experiences, needs, and preferences were already part of routine care to some extent, but were not systematically initiated or supported by the visual communication tool. Their occurrence varied between HCPs and older adults and depended on their willingness to initiate or engage in such conversations.

Despite limited integration of the visual communication tool, older adults generally expressed appreciation for the care and communication they received during rehabilitation. Some participants who had not used the tool nevertheless recognised its potential value for supporting communication between older adults and HCPs.

> *“No, I never saw this at all, but it could have helped a great deal.”* Older adult 1

### Perceived quality of GR

Limited efficacy testing, was done by using the Generic Compass questionnaire (9). The questionnaire assessed older adults’ perceived quality of GR across domains related to person-centred care, including being listened to, involvement in care planning, alignment of care with individual preferences, and support for independence. Questionnaires were administered to separate groups of older adults before introduction of the intervention (T0) and during the feasibility phase (T1). Scores were compared descriptively to explore differences in perceived quality of GR.

#### Baseline Measurement (T0)

Prior to the start of the study, 30 older adults completed the Generic Compass questionnaire (Table 3). Mean scores ranged from 6.6 to 7.9 for items concerning older adults’ experiences of care (Figure 2). The highest mean score concerned encouragement to remain as independent as possible (mean 7.9, SD 1.8), whereas lower scores were observed for whether care fitted the way older adults wanted to live their lives (mean 6.6, SD 2.8) and whether care was planned collaboratively (mean 6.7, SD 2.7).

#### Measurement During The Feasibility Phase (T1)

During the feasibility phase, 19 older adults (Table 3) completed the questionnaire (Figure 2). Mean scores for items concerning older adults’ experiences of care ranged from 7.7 to 8.7. The highest mean scores concerned encouragement to remain independent (mean 8.7, SD 0.9), confidence in HCPs’ knowledge and expertise (mean 8.6, SD 1.0), and HCPs monitoring how the older adult was doing (mean 8.5, SD 1.2).

**Table 3.** Participants Questionnaire T0 and T1.

| **Older adults** | **T0 N= 30** |  | **T1 N= 19** |  |
|---|---|---|---|---|
| **Sex (male/female)** | 16/14 |  | 8/11 |  |
| **Age (years) mean (sd)** | 75.7 (6.8) |  | 75.8 (7.1) years |  |
| **Diagnose,** n | Orthopedic surgery<br>Other<br>Trauma<br>Stroke<br>Oncology<br>General medical conditions<br>Pulmonary disease<br>Amputation | 8<br>4<br>4<br>4<br>2<br>4<br>2<br>2 | Orthopedic surgery<br>Other<br>Trauma<br>Stroke<br>Oncology<br>General medical conditions<br>Pulmonary disease | 6<br>2<br>4<br>4<br>1<br>1<br>1 |
| **Length of stay (days) median (IQR)** | 28.5 (15-62) |  | 19 (11.5-28) |  |

…

**Figure 2.**
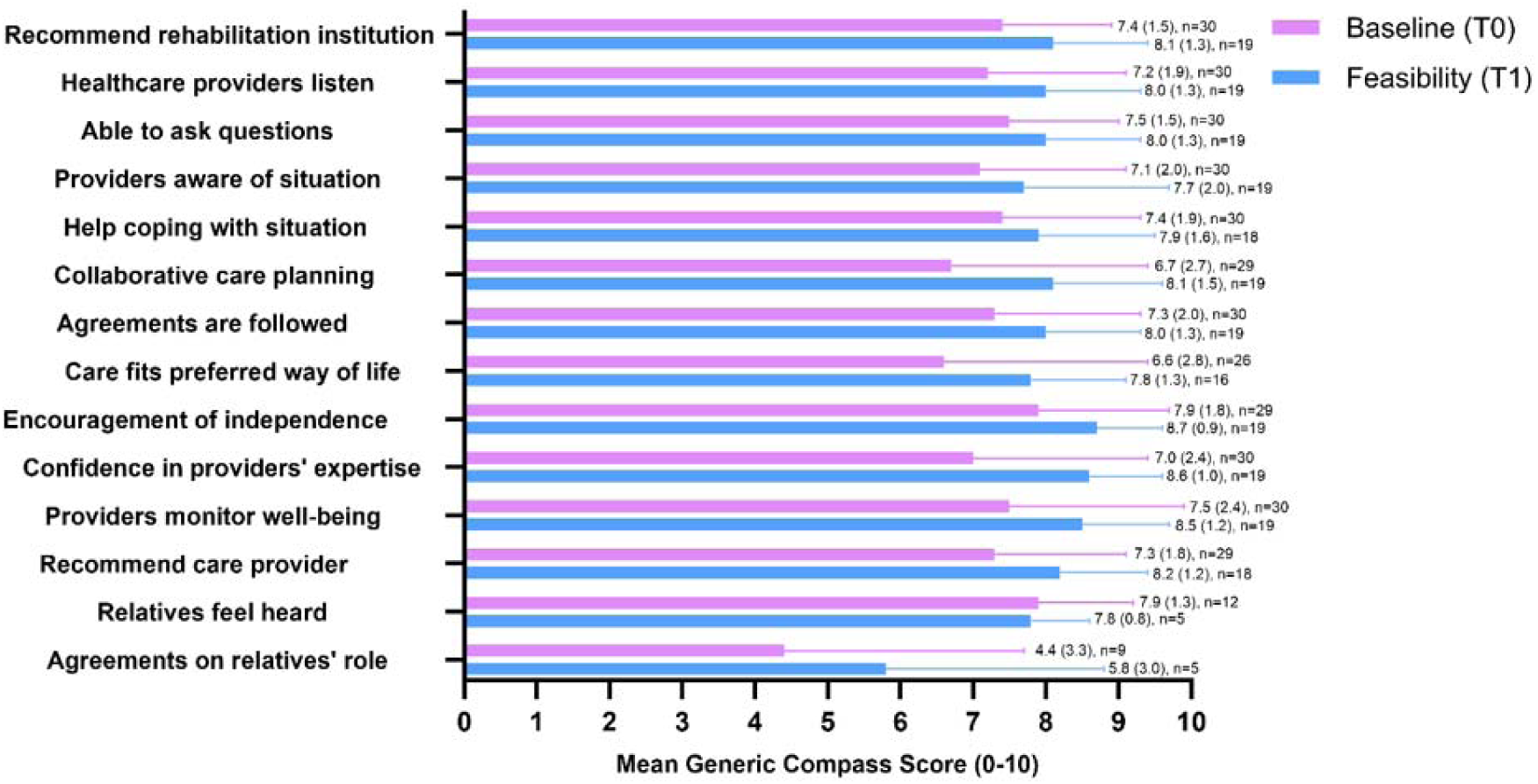
Outcome questionnaire Generic Compass. Question wording has been abbreviated for clarity. The complete wording of all questions is provided in Appendix 4.

Mean scores during the feasibility phase were numerically higher than baseline scores for most items. Although the two measurements involved different groups of older adults, they were rather comparable (Table 3). The length of stay, which was longer at T0, largely due to four older adults with relatively long rehabilitation trajectories.

## Discussion

The aim of this study was to explore the feasibility of the See, Listen, Act intervention, designed to support HCPs in recognising and incorporating older adults’ perspectives on the quality of GR into everyday practice. Feasibility differed across intervention components: the educational programme was generally valued and stimulated reflection, whereas use of the visual communication tool and structured discharge conversation remained limited and integration into routine practice was challenging. These findings are discussed through the six areas of the Bowen feasibility framework examined in this study (8): acceptability, implementation, practicality, adaptation, integration, and limited efficacy testing.

The findings concerning acceptability differed across intervention components. This is consistent with acceptability as a multidimensional and subjective construct, reflecting perceptions of an intervention’s appropriateness, burden, and potential value (12). Acceptability should therefore not be inferred from uptake alone or assumed to be uniform across intervention components or individuals (13). In particular, the mixed experiences with the visual communication tool raise questions about the added value of routinely using a structured communication tool for every older adult. A more flexible approach may better fit the person-centred principles underlying the intervention, particularly because what matters to older adults, and how they prefer to communicate or be involved, may differ between individuals and change throughout rehabilitation (3).

Importantly, limited use of the visual communication tool should not be equated with an absence of person-centred practice. Older adults also reported positive experiences of being listened to, communicated with, and treated as individuals when the tool had not been used. Conversely, use of a tool does not in itself demonstrate that care is experienced as person-centred. Evaluation should therefore distinguish between use of an intervention component, professional behaviour, and the older adult’s experience of care.

Regarding implementation, positive experiences with the intervention did not translate into consistent use of all intervention components by HCPs. Initial implementation was actively supported by the embedded researcher. Facilitation can support professionals and teams in adopting and applying new practices within their specific context (14, 15), but sustained implementation also requires internal implementation capacity and ownership among the professionals and teams expected to continue the practice (16). Although this study cannot determine whether researcher involvement contributed to limited ownership, the findings underline the importance of planning the transfer from researcher-led facilitation to responsibility within the rehabilitation team.

The practicality of the intervention depended both on the conditions of everyday GR and on its fit with a heterogeneous population. Time, workload, and competing demands affected opportunities to use additional structured approaches, consistent with evidence that available resources and compatibility with existing workflows influence implementation (17). In addition, communication approaches may need to be used differently with older adults with varying cognitive and communication abilities. Practicality in GR therefore requires sufficient flexibility to accommodate both clinical working conditions and differences between individual older adults.

Organisational readiness was not systematically assessed before the feasibility phase. In retrospect, assessing available resources, management support, competing priorities such as staffing pressures and high workload, and capacity for change could have identified implementation constraints earlier. Organisational readiness reflects both commitment to change and collective confidence in the capability to implement it and is influenced by available resources and situational factors (18, 19). The turnover of managers and HCPs during the study may also have disrupted continuity of implementation support and shared ownership. The findings therefore do not allow difficulties related to the intervention itself to be clearly separated from those related to the organisational context. An organisational readiness assessment may therefore be valuable before further implementation of the See, Listen, Act intervention (20).

The findings concerning adaptation illustrate that co-creation during intervention development does not eliminate the need for refinement during implementation. The study identified potential adaptations, whether these improve feasibility requires further evaluation. Further development should focus on increasing the accessibility and tailored use of the visual communication tool while preserving its intended function of supporting conversations about the quality of GR that are important to the individual older adult. Refinement should also address how expectations are discussed and how older adults receive answers to the information they share. Similarly, the distinct purpose of the structured discharge conversation in relation to existing discharge procedures requires clarification; relevant elements may be better incorporated into existing practices than introduced as an additional conversation.

Adaptation is increasingly understood as an iterative process through which intervention content or delivery is modified to improve fit with the population and implementation context (21, 22). The next iteration of the See, Listen, Act intervention should therefore focus on retaining the intended functions of its components rather than necessarily preserving their current form.

The limited integration of the intervention into routine practice highlights that co-creating an intervention and embedding it in everyday care are distinct processes. One interpretative lens is Normalization Process Theory (NPT), which emphasises the collective work involved in developing shared understanding, engaging professionals, incorporating a practice into everyday work, and appraising its value (23). In this study, responsibility for continued use was not consistently established across disciplines and intervention components were not routinely incorporated into existing workflows. The implementation challenge was therefore not only whether individual HCPs were willing to use the intervention, but whether the multidisciplinary team could collectively organise and sustain the work involved.

Co-creation may enhance relevance, contextual fit, and acceptability, but does not in itself ensure implementation (24, 25). Future development should therefore combine continued involvement of older adults and HCPs with explicit attention to implementation from an early stage. A determinant framework such as the Consolidated Framework for Implementation Research (CFIR) may provide a structured approach to identifying and understanding contextual factors that could influence implementation (26). Such an assessment does not in itself resolve implementation challenges, but may help identify factors that require attention when developing and evaluating implementation strategies, including multidisciplinary ownership, responsibilities, and alignment with existing work processes.

Limited efficacy testing provided descriptive information on older adults’ perceived quality of GR. Although this study was designed as a feasibility study, Generic Compass (9) scores were higher during the feasibility phase than before introduction of the intervention. The extent to which the observed differences may be associated with the See, Listen, Act intervention remains unknown. The findings should therefore be interpreted as descriptive only, as this study was not designed or powered to determine effectiveness and separate groups were assessed.

Nevertheless, perceived quality of GR represents an important outcome for future evaluation because it reflects the ultimate purpose of the intervention. Future studies should distinguish between implementation of intervention components, changes in professional behaviour, and how older adults experience the quality of their rehabilitation. Recurring measurement of perceived quality may additionally support quality improvement, provided that feedback is interpreted and translated into improvement actions rather than merely collected (27, 28). The suitability of the Generic Compass for longitudinal monitoring, including its responsiveness to change, requires further investigation.

Taken together, the findings support further refinement and feasibility testing of the See, Listen, Act intervention before considering routine implementation as a standardised multicomponent intervention. The educational programme may provide a useful basis for reflection on the perspective of older adults, while the other components require further refinement and flexible integration into existing practice. The next phase should combine refinement of the intervention with explicit implementation planning. Ultimately, successful implementation should be judged by whether older adults’ perspectives on the quality of GR are recognised and incorporated into the care they receive.

### Strengths and limitations

This study has several strengths. First, the intervention was developed through a co-creation process involving HCPs and an older adult undergoing rehabilitation, informed by findings from previous studies on older adults’ perspectives on the quality of GR. This enabled the intervention to incorporate both the perspective of older adults and insights from multidisciplinary everyday practice. Second, the feasibility design of this study provided complementary qualitative insights into intervention feasibility and exploratory quantitative data on older adults’ perceived quality of GR.

Several limitations should also be considered. First, this evaluation provides limited insight into the long-term sustainability of the intervention or whether increased awareness was sustained and translated into changes in professional behaviour. The reported value of the educational programme should therefore not be interpreted as evidence of sustained behavioural change. Second, the study was conducted in a single rehabilitation setting, which may limit the transferability of the findings to GR settings with different organisational structures, populations, or ways of working. The considerable organisational instability during the study further limits conclusions about feasibility under stable conditions.

Third, limited-efficacy testing involved small, independent groups of older adults assessed before and after intervention introduction. Although Generic Compass scores were descriptively higher after intervention introduction, differences in group composition and other changes over time cannot be ruled out as alternative explanations.

Fourth, qualitative data from HCPs during the later feasibility phase were limited. The planned focus groups could not be conducted because insufficient HCPs were available to participate, and insights into implementation and integration therefore relied partly on written feedback, informal conversations, and observations recorded in the research log. This limited the opportunity to explore HCPs’ experiences and perspectives on the intervention systematically and in greater depth.

Finally, the embedded researcher played a dual role as both facilitator and evaluator. This close involvement provided detailed insight into the implementation process and enabled ongoing engagement with HCPs, but may also have influenced participants’ behaviour or responses and the interpretation of the findings. Although interpretations were discussed within the research team, the researcher’s involvement should be considered when interpreting the qualitative findings.

### Implications for practice

The findings suggest that education can provide HCPs with opportunities to reflect on rehabilitation from the perspective of older adults and on their own professional practice. Person-centred practice involves using intervention components in ways that are responsive to the individual older adult and the clinical context. A visual communication tool or structured conversation may support HCPs in eliciting what matters to an older adult, but the relevance of individual components may vary throughout rehabilitation. Their use therefore requires professional judgement to determine which component and mode of delivery are appropriate at a particular point in the rehabilitation trajectory. Such tailored use should be considered part of the intervention approach, rather than an optional decision about whether to apply the intervention at all. At team and organisational level, clearly defined responsibilities, integration with existing workflows, and support for multidisciplinary reflection are important when introducing approaches intended to strengthen attention to the perspective of olders adult in everyday GR.

### Implications for research

Future research should distinguish between intervention use, changes in HCPs’ awareness and professional behaviour, and older adults’ experiences of the quality of GR. These outcomes are related but do not necessarily occur together. Longitudinal research could examine whether educational approaches that stimulate perspective-taking and reflection are followed by changes in professional behaviour and whether such changes are ultimately reflected in how older adults experience their rehabilitation. Evaluation should therefore extend beyond adherence to specific intervention components and include measures of professional behaviour and older adults’ perceived quality of GR.

Future implementation research should also examine how person-centred practices can be integrated and sustained within routine GR, including which implementation strategies are appropriate and how responsibilities can be transferred from researcher-led facilitation to multidisciplinary teams. Building on the present feasibility study, frameworks such as Normalization Process Theory could be used prospectively to guide implementation planning and evaluation, with attention to collective ownership, integration with existing workflows, and ongoing appraisal of new practices (29, 30). A further feasibility phase should also assess whether the planned data collection can be completed without undue burden on participants and staff, and apply predefined feasibility criteria to inform decisions about progression to a larger study. Such research could inform the further refinement and implementation of the See, Listen, Act intervention before proceeding to a larger-scale evaluation of its effectiveness.

## Conclusion

This feasibility study suggests that the educational programme within the See, Listen, Act intervention was well accepted and can encourage HCPs to reflect on older adults’ perspectives on the quality of GR, while integrating the visual communication tool and structured discharge conversation into routine practice remained challenging. Feasibility differed across intervention components, highlighting the importance of aligning interventions with older adults’ individual needs and preferences, existing workflows, and organisational conditions. Further refinement should therefore focus on flexible use of the intervention components supported by a structured implementation strategy with clear ownership and responsibilities. Future research should examine whether a refined intervention can improve professional practice and older adults’ perceived quality of GR.

## Data Availability

The data underlying the findings of this study are not publicly available due to ethical and privacy considerations related to the sensitive nature of the interview and questionnaire data collected from rehabilitation participants. Participants provided informed consent for the anonymised reporting of the study findings. The study was approved by the ethics committee of Amsterdam UMC.

## Availability of data and materials

the data will be made available, from the corresponding author on reasonable request

