## Appendix 1-4 for "Feasibility of the ‘See, Listen, Act’ intervention to address older adults’ perspectives on quality of rehabilitation"

Appendixes

Appendix 1 development of the intervention See, Listen, Act

#### **Development team**

A purposively sampled multidisciplinary development team was established to reflect the range of perspectives involved in geriatric rehabilitation (GR). The team consisted of nine participants: an older adult, an elderly care physician, an occupational therapist, a physiotherapist, a nurse, a manager, a team coach, a facility staff member, and an activity coordinator. All participants provided informed consent and were invited to participate in the co-creation sessions.

Throughout the development process, findings from our previous studies on older adults’ experiences of GR were incorporated alongside the experiences and perspectives of the development team. This ensured that the development process was informed by both the older adult perspective on quality of GR and the realities of multidisciplinary clinical practice. The co-creation sessions were audio-recorded to capture the discussions, preferences, and priorities that informed the development of the intervention.

### Co-creation approach

A Design Thinking approach was used as the overarching framework to structure the co-creation process (1, 2). This approach supported an iterative process of empathising, idea generation, prioritisation, prototyping, and refinement, with the aim of developing an intervention that reflected both the older adult perspective and the realities of daily GR practice.

Four structured co-creation sessions were facilitated by the researcher (AL). Participants were introduced to findings from previous studies on older adults’ experiences of GR, including the previously developed VR movie, and were encouraged to combine these insights with their own experiences and perspectives. Ideas for translating these insights into daily clinical practice were generated collaboratively and further developed within the group. Proposed ideas were presented, discussed, and prioritised through voting, after which the preferred components were selected through group consensus. Based on these outcomes, AL developed a draft intervention, which was subsequently reviewed and refined with the development team.

### Development process

| Session | Design thinking phase | Aim | Activities | Output/next step |
| --- | --- | --- | --- | --- |
| 1 | Empathise | Develop a shared understanding of quality of GR and explore different perspectives on what constitutes high-quality care. | Prior to the session, participants were invited to take photographs representing quality of care. As no photographs were submitted, descriptive keywords were used instead. Findings from previous research on the older adult perspective were introduced and participants discussed similarities and differences between perspectives and the shared objective of the development process. | Shared understanding of relevant aspects of quality of GR and the older adult perspective, providing a starting point for exploring where these aspects could be addressed during the rehabilitation trajectory. |
| 2 | Define & ideate | Identify key moments in the rehabilitation trajectory where perceived quality of care could be influenced and generate potential approaches for improvement. | The rehabilitation journey was mapped collectively. Using the 5Ws framework (who, what, why, where, and when), participants explored key moments, exchanged experiences, and generated potential ideas for translating insights from the older adult perspective into practice. Participants subsequently worked in pairs to further develop one selected idea. | Initial intervention ideas were developed. Each pair prepared a proposal for presentation and discussion during the third session. |
| 3 | Ideate & prioritise | Compare and prioritise the proposed intervention ideas. | Participants presented their proposals to the development team. Proposed ideas included information booklets for newly employed staff and newly admitted older adults, an exit conversation at discharge, education for HCPs, greater clarity regarding ward rules, and approaches aimed at better understanding the individual older adult. Ideas were discussed and prioritised through voting, followed by group discussion. | Education combined with structured information provision and an exit conversation at discharge emerged as the preferred components. Based on these outcomes, AL developed a draft intervention integrating the selected components. |
| 4 | Prototype & refine | AL presented the draft intervention based on the components prioritised during session 3. Together with the development team, the educational component was further specified and the structured information component was developed into a visual communication tool intended to support conversations about the older adult’s needs, values, and preferences throughout rehabilitation. The exit conversation was further developed as a structured opportunity to reflect on the rehabilitation experience at discharge and is named as discharge conversation. Participants reviewed the feasibility and practical application of the components and developed the format of the kick-off meeting used to introduce the intervention to HCPs. |  | Consensus was reached on the final intervention and its introduction into practice, resulting in three interrelated components: an educational programme for HCPs, a visual communication tool used throughout rehabilitation, and a structured discharge conversation. |

### Final intervention

The co-creation process resulted in a multicomponent intervention aimed at translating insights from the older adult perspective into routine GR practice. The intervention comprised three interrelated components: (1) an educational programme for HCPs, (2) a visual communication tool used throughout the rehabilitation trajectory, and (3) a structured discharge conversation.

**1. Educational programme for HCPs**

Prior to implementation on the rehabilitation ward, HCPs were introduced to the intervention during a kick-off meeting and participated in a structured training session. The training aimed to increase awareness of the older adult perspective and stimulate reflection on everyday professional practice. It included a 15-minute VR movie developed and tested in a previous study (3), practical exercises, role-play, guided reflection, and practice using the visual communication tool. HCPs also received guidance on how to conduct the exit conversation.

**2. Visual communication tool**

During admission, the visual communication tool was introduced to support conversations about the older adult's needs, values, and preferences. The tool was completed together with the older adult and could also involve an informal caregiver. It remained available in the older adult's room throughout the rehabilitation trajectory and could be updated when needs or preferences changed.

**3. Discharge conversation**

At discharge, an HCP conducted a structured discharge conversation with the older adult, using the visual communication tool to reflect on the rehabilitation experience and perceived quality of care. Following the conversation, one key insight was shared with the rehabilitation team to support collective reflection and learning.

Throughout the educational sessions, a logbook was maintained to document participants' initial responses and observations. These responses could broadly be divided into two categories. First, participants reflected on the impact of the training itself, with increased insight and awareness being the most frequently reported outcomes. Second, participants evaluated the educational sessions as highly informative and valuable for their professional practice.

1.	Roberts JP, Fisher TR, Trowbridge MJ, Bent C. A design thinking framework for healthcare management and innovation. Healthc (Amst). 2016;4(1):11–4.

2.	Bogaert L, Depreitere B, Peters S, Thys T, Brumagne S, Schelfaut S, et al. The Infinity Loop of Healthcare Innovation: Development of an Integrated Rehabilitation Pathway for Lumbar Fusion Surgery Through Design Thinking. Int J Integr Care. 2025;25(2):11.

3.	Lubbe A, Pol MC, Groen WG, van den Berg J, Hertogh C, Buurman B, et al. Experiencing geriatric rehabilitation through the older adult's eyes: a mixed methods evaluation study of a virtual reality intervention among healthcare professionals. Age Ageing. 2026;55(6).

### Appendix 2 visual communication tool

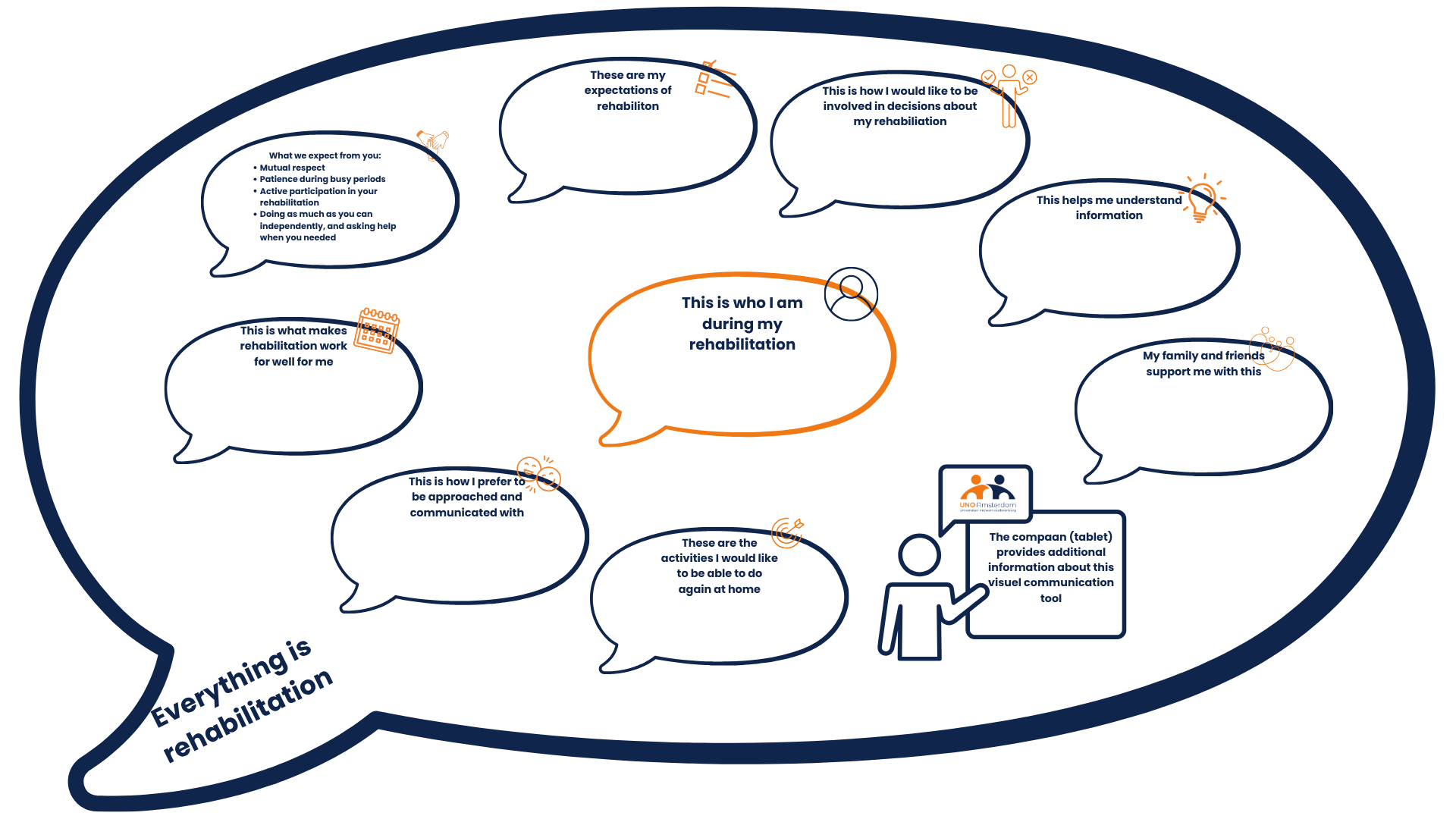

Appendix 3 Topic List interviews

#### Topic Guide for Interviews with Older Adults Undergoing Rehabilitation

##### General experiences

How did you experience your rehabilitation?

What does rehabilitation mean to you?

What, in your opinion, constitutes high-quality geriatric rehabilitation?

To what extent did your experiences match your expectations?

##### Rehabilitation process

Did you feel involved in your rehabilitation process?

Did you have the opportunity to participate in decision-making regarding your rehabilitation?

How did you experience your rehabilitation care plan?

##### Intervention-specific experiences

How did you experience the visual communication tool? Did it help you express your wishes, needs, and personal boundaries?

How did you experience the discharge conversation?

Did you feel that healthcare professionals paid attention to you as a person, rather than only as a patient?

##### Closing questions

Do you have any suggestions or recommendations for the healthcare professionals?

If you were to rate your rehabilitation experience, what score would you give it (0–10)?

Appendix 4 Generic compass

#### Net Promoter Score (NPS)

To what extent would you recommend rehabilitation at Flevoburen to your friends, family, or colleagues?

| 1 | 2 | 3 | 4 | 5 | 6 | 7 | 8 | 9 | 10 |
| --- | --- | --- | --- | --- | --- | --- | --- | --- | --- |

#### Generic Compass (Patient Experience Questionnaire)

##### Instructions

#### For most questions, please select one answer that best reflects your experience.

#### If you wish to change an answer, place brackets around your original response and select your new answer.

#### This questionnaire may also be completed by a family member or informal caregiver on behalf of, or together with, the person receiving care.

##### Questions about your experiences with healthcare professionals

Please do not mention the names of healthcare professionals in your comments.

For Questions 1–10, please indicate your answer on the following scale:

1 = Not at all  10 = Completely  N/A = Not applicable

|  | 1 | 2 | 3 | 4 | 5 | 6 | 7 | 8 | 9 | 10 | N/A |
| --- | --- | --- | --- | --- | --- | --- | --- | --- | --- | --- | --- |
| 1. Do you feel that the healthcare professionals listen to you? |  |  |  |  |  |  |  |  |  |  |  |
| Comments: | | | | | | | | | | | |
| 2. Can you ask the healthcare professionals your questions? |  |  |  |  |  |  |  |  |  |  |  |
| Comments: | | | | | | | | | | | |
| 3. Do the healthcare professionals understand your situation? |  |  |  |  |  |  |  |  |  |  |  |
| Comments: | | | | | | | | | | | |
| 4. Do the healthcare professionals help you cope with your situation? |  |  |  |  |  |  |  |  |  |  |  |
| Comments: | | | | | | | | | | | |
| 5. Is your care planned together with you, your family or informal caregivers, and the healthcare professionals? |  |  |  |  |  |  |  |  |  |  |  |
| Comments: | | | | | | | | | | | |
| 6. Do the healthcare professionals keep the agreements that have been made? |  |  |  |  |  |  |  |  |  |  |  |
| Comments: | | | | | | | | | | | |
| 7. Does the care fit the way you want to live your life? |  |  |  |  |  |  |  |  |  |  |  |
| Comments: | | | | | | | | | | | |
| 8. Do the healthcare professionals encourage you to do as much as possible independently? |  |  |  |  |  |  |  |  |  |  |  |
| Comments: | | | | | | | | | | | |
| 9. Do you have confidence in the knowledge and expertise of the healthcare professionals? |  |  |  |  |  |  |  |  |  |  |  |
| Comments: | | | | | | | | | | | |
| 10. Do the healthcare professionals monitor how you are doing? |  |  |  |  |  |  |  |  |  |  |  |
| Comments: | | | | | | | | | | | |

11. To what extent would you recommend this healthcare provider to other people in a similar situation? Please select one answer.

0 = Definitely would not recommend  10 = Definitely would recommend

| 0 | 1 | 2 | 3 | 4 | 5 | 6 | 7 | 8 | 9 | 10 |
| --- | --- | --- | --- | --- | --- | --- | --- | --- | --- | --- |

##### Questions for the informal caregiver

The following questions are intended for your informal caregiver (family member or close friend involved in your care). These questions should be completed by one of your informal caregivers. If you do not have an informal caregiver, or if they are unable to complete the questionnaire, these questions may be left unanswered.

12. As an informal caregiver, do you feel that the healthcare professionals listen to you? Please select one answer. 1 = Not at all  10 = Completely

| 1 | 2 | 3 | 4 | 5 | 6 | 7 | 8 | 9 | 10 |
| --- | --- | --- | --- | --- | --- | --- | --- | --- | --- |
| Comments: | | | | | | | | | |

13. Have clear agreements been made about your role as an informal caregiver in supporting your relative or friend? Please select one answer. 1 = Not at all  10 = Completely

| 1 | 2 | 3 | 4 | 5 | 6 | 7 | 8 | 9 | 10 |
| --- | --- | --- | --- | --- | --- | --- | --- | --- | --- |
| Comments: | | | | | | | | | |

14. Is there anything else you would like to share with us?

What went well?

What could be improved?
